# Causal modeling quantifies drivers of gross motor function in a population-based cerebral palsy registry

**DOI:** 10.64898/2026.12.14.26370440

**Authors:** Thanasis Triantafyllou, Marco Scutari, Maria Balla, Yannis Panagakis, Antigone Papavasiliou, Giorgos Papanastasiou

**Affiliations:** Archimedes, Athena Research Center, Athens, Greece; Istituto Dalle Molle di Studi sull’Intelligenza Artificiale (IDSIA), Lugano, Switzerland; Iaso Children’s Hospital, Athens, Greece; National and Kapodistrian University of Athens, Athens, Greece; Mathematics Research Centre, Academy of Athens, Athens, Greece

## Abstract

Cerebral palsy (CP) is among the most common childhood physical disabilities, yet causal drivers of motor severity remain unquantified. From 1,093 children in a population-based Surveillance of Cerebral Palsy in Europe registry across 17 Athens centers, we learned a causal Bayesian network of gross motor function across 29 variables. Structures learned under developmental ordering were averaged across bootstrap resamples of multiply imputed datasets (cross-validated AUC 0.90). Interventional analysis quantified each variable’s total causal effect with confidence intervals. Beyond concurrently recorded fine motor function and CP subtype, unilateral lesions and gray matter injury lowered the odds of assisted ambulation through CP subtype (ORs 0.18–0.21 and 0.52 versus white matter, respectively), while perinatal factors were not significant. Most relationships are already recognized, and our contribution is to quantify them. Applied across national registries, our framework can show which causal paths generalize and which are registry-specific.

## 2 Introduction

Cerebral palsy (CP) is among the most common physical disabilities of early childhood, arising from a non-progressive interference, lesion, or abnormality of the developing brain [1]. Based on a meta-analysis [2], birth prevalence is approximately 1.6 per 1000 live births in high-income countries. CP is heterogeneous by definition, as the same diagnosis can be given to children who walk without assistance and children who depend on others for all movement functions. Functional level determines service need, family burden, and long-term lifestyle. Clinicians can already classify CP and functional severity through reliable, valid and internationally accepted classification systems, such as those used by the Surveillance of Cerebral Palsy in Europe (SCPE) network [1, 3]. The factors that shape functional severity are also known, but how much each weighs, and whether this varies between countries, has not been quantified. Quantifying these known relationships could inform service planning, family counseling, and cross-registry comparison.

The SCPE network records children with CP under a common protocol, from maternal background, pregnancy, delivery, and the neonatal period, through neuro-imaging and childhood function [3]. CP is classified into spastic unilateral, spastic bilateral, dyskinetic, and ataxic subtypes [3]. Gross motor function is classified with the Gross Motor Function Classification System (GMFCS) into five ordinal levels based on self-initiated movement [4], fine motor function with the five-level Bimanual Fine Motor Function (BFMF) classification [5], and brain imaging with the patterns of the MRI Classification System (MRICS) [6], together with the side of the lesion [7]. The protocol also records genetic syndromes and neonatal seizures.

Common associated impairments, such as intellectual disability [8], epilepsy [9, 10], and visual and hearing impairment, are also recorded. Because all SCPE registries use the same definitions, these records are comparable between countries.

Recent studies develop predictive models of intellectual disability in children with CP, evaluated on held-out data and interpreted post hoc through variable selection or importance ranking [11, 12]. Such models can only rank inputs by their contribution to prediction but cannot distinguish a variable that acts on the outcome from one that merely covaries with it, nor a variable with no effect from one whose effect is fully mediated [13]. The recent cerebral palsy directed acyclic graph (CP-DAG) encodes the *etiology* of CP, built by expert consensus rather than discovered from patient data [14]. Its arcs specify which factors cause which, but carry no parameters or effect sizes, so it cannot yet quantify the strength of these relationships through interventional analysis. Our work differs on two fronts. First, we model what shapes *functional severity* once CP is present, taking the diagnosis as given and GMFCS as the outcome. Second, we learn the structure from registry data and use interventional analysis to quantify each path to GMFCS, and to its main mediator, CP subtype, with confidence intervals (CIs).

A Bayesian network (BN) is a probabilistic graphical model that represents variables and their conditional dependencies through a directed acyclic graph (DAG) [13, 15]. In a recent exemplar on nationwide US health records, consensus causal BNs independently recovered many phenotypes from earlier work on the same populations [16], then separated direct from mediated paths, measured them through interventions, and held their performance in unseen cohorts [17]. Under the assumptions of no unobserved confounding and faithfulness, arcs in a BN can be read as direct causal relationships, allowing causal effects to be identified and estimated [13]. Because a BN is generative, a single fitted model can be queried in any direction and intervened upon, so it can both classify an outcome and quantify how each variable shifts its odds, directly or through intermediate variables. For perinatal exposures, where randomized trials are neither ethical nor feasible, registries are often the only evidence. Causal claims from registry data rest on assumptions, such as temporal order and no unmeasured confounding, that must be stated explicitly and, where testable, evaluated thoroughly against held-out data, structural stability, and clinical knowledge.

From 1,093 children in a population-based SCPE registry covering 17 reporting centers in the Athens metropolitan area (Attica), we learned a causal BN over 29 clinical variables, with independent versus assisted ambulation (binarized GMFCS) as the outcome. The registry data had considerable missingness, highest in lesion laterality (41.6%) and the neuro-imaging pattern (33.9%), which can bias the learned structure unless appropriately accounted for [18, 19]. To handle this missingness and reduce variance in the structure, we learned networks across bootstrap resamples of multiply imputed datasets and averaged them into a consensus DAG [17, 20, 21, 22, 23]. The model classified ambulation with an area under the receiver operating characteristic (ROC) curve (AUC) of 0.90 (95% CI 0.89-0.92), and an accuracy of 0.84 (0.81-0.86) in 10-fold cross-validation, and interventional analysis quantified the total effect of each variable, through direct and mediated paths, on the odds of assisted ambulation, with bootstrap CIs. The largest effects came from BFMF and CP subtype: BFMF levels III/IV/V raised the odds of assisted ambulation, and unilateral spastic CP lowered them relative to bilateral spastic CP, quantifying their known association with gross motor function [5, 7]. Beyond these, unilateral lesions and gray matter injury lowered the odds through CP subtype, relative to bilateral lesions and white matter injury, while perinatal factors did not. Two pediatric neurologists found the structure and effects consistent with clinical knowledge, and concluded that the model quantifies what descriptive data cannot, i.e., the magnitude and uncertainty of each effect, and whether it acts directly or through mediators. These estimates offer registries using SCPE classifications a reference for testing which causal paths generalize and which are registry-specific.

## 3 Results

Our analysis proceeded in four steps (Figure 1). (1) We pre-processed the registry, engineered features with the clinical team’s guidance, and analyzed the pattern of missing data, which left 29 clinical variables. We then filled missing values using multiple imputation before training any model. (2) We learned a consensus DAG across the imputed datasets and evaluated its classification of assisted ambulation against logistic regression and support vector machine (SVM) baselines, all within the same 10-fold cross-validation and imputations. (3) We then intervened on each variable in the DAG to estimate its effect on the odds of assisted ambulation, and on three secondary outcomes along the lesion pathway: CP subtype, neuro-imaging pattern, and lesion laterality. Each effect is reported with a CI that accounts for uncertainty in imputation, parameters, and the learned structure, and with a p-value adjusted for multiple testing. (4) Finally, two pediatric neurologists on our team reviewed the DAG and the interventional results for clinical plausibility.

**Figure 1.**
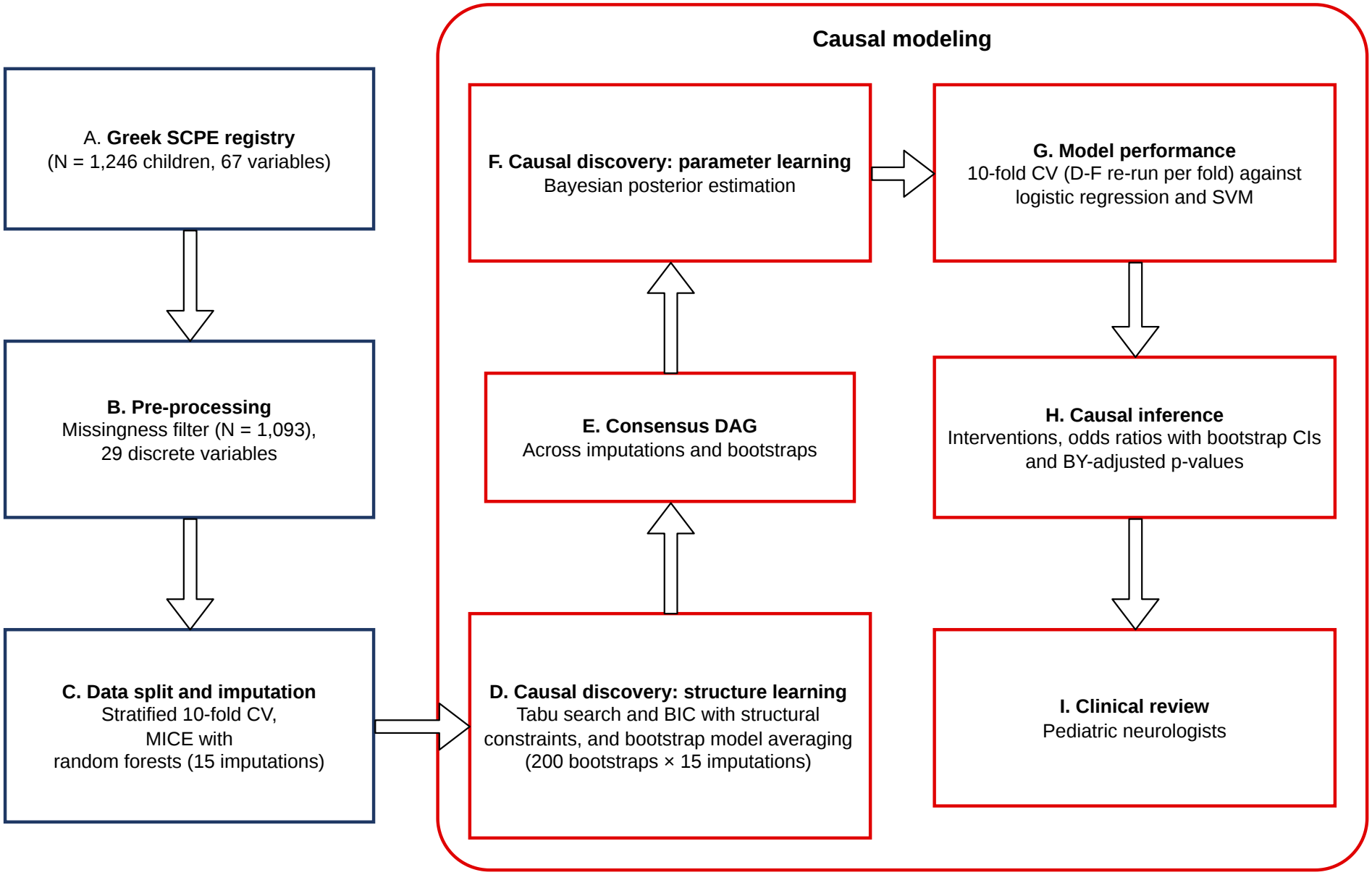
Study workflow. Data preparation (blue): records of 1,246 children in the Greek SCPE registry were filtered for missingness (1,093 children, 29 variables), split into stratified 10-fold cross-validation sets, and multiply imputed with MICE using random forests (15 datasets). Causal modeling (red): structure learning identified DAGs by tabu search with BIC under structural constraints on 200 bootstrap samples of each imputed dataset, bootstrap model averaging combined the learned DAGs into a consensus DAG, and parameter learning used Bayesian posterior estimation. Steps D–F were run within each fold to compare predictive performance with logistic regression and an SVM (G), and on all 1,093 children for causal inference (H), which estimated interventional ORs with bootstrap CIs and BY-adjusted p-values. In the clinical review (I), two pediatric neurologists assessed the DAG and the interventional results. SCPE: Surveillance of Cerebral Palsy in Europe, CV: cross-validation, MICE: multiple imputation by chained equations, BIC: Bayesian Information Criterion, DAG: directed acyclic graph, SVM: support vector machine, OR: odds ratio, CI: confidence interval, BY: Benjamini–Yekutieli.

### 3.1 Participants

Tables 1 and 2 show the characteristics of the 1,038 children with a recorded GMFCS level, independently ambulant (N = 457) or needing assistance (N = 581). Gestational age and multiple birth were similar between the groups (42.0% and 43.4% born before 32 weeks). Unilateral spastic CP (44.4% versus 1.7%), unilateral lesions (24.7% versus 6.0%), and predominant gray matter injury (16.4% versus 6.9%) were far more common among independently ambulant children, and BFMF levels III/IV/V (9.2% versus 74.4%) were more common among children needing assistance, all variables with significant effects on assisted ambulation (Section 3.4). Boys were the majority in both groups but more frequent among independently ambulant children (61.7% versus 54.6%). Neonatal seizures (7.9% versus 16.5%), neonatal intensive care unit (NICU) admission (70.5% versus 79.2%), epilepsy (26.5% versus 52.0%), and intellectual disability grades 2/3/4 (17.1% versus 60.1%) were more common among children needing assistance. Lesion laterality and the neuro-imaging pattern were missing at similar rates in both groups (39.2–41.7% and 32.0–33.3%), whereas intellectual disability grade was missing more often among independently ambulant children (42.5% versus 15.3%).

**Table 1:** Background, perinatal and neonatal characteristics of the study participants by GMFCS level, values are N (%). The 55 children without a recorded GMFCS level are not included (Total = 1,038).

| Variable | Independent<br>(I/II)<br>N=457 | Assisted<br>(III/IV/V)<br>N=581 |
|---|---|---|
| Sex |  |  |
| Male | 282 (61.7) | 317 (54.6) |
| Female | 175 (38.3) | 264 (45.4) |
| Missing | 0 (0.0) | 0 (0.0) |
| Number of babies |  |  |
| Singleton | 320 (70.0) | 426 (73.3) |
| Twins | 104 (22.8) | 118 (20.3) |
| Triplets | 19 (4.2) | 15 (2.6) |
| Missing | 14 (3.1) | 22 (3.8) |
| Duration of pregnancy |  |  |
| <28 weeks | 64 (14.0) | 82 (14.1) |
| 28–31 weeks | 128 (28.0) | 170 (29.3) |
| 32–36 weeks | 97 (21.2) | 118 (20.3) |
| ≥37 weeks | 150 (32.8) | 175 (30.1) |
| Missing | 18 (3.9) | 36 (6.2) |
| Birth weight |  |  |
| <1000 g | 56 (12.3) | 71 (12.2) |
| 1000–1499 g | 122 (26.7) | 130 (22.4) |
| 1500–2499 g | 100 (21.9) | 169 (29.1) |
| ≥2500 g | 160 (35.0) | 188 (32.4) |
| Missing | 19 (4.2) | 23 (4.0) |
| NICU admission |  |  |
| Yes | 322 (70.5) | 460 (79.2) |
| No | 119 (26.0) | 99 (17.0) |
| Missing | 16 (3.5) | 22 (3.8) |
| Neonatal seizures |  |  |
| Yes | 36 (7.9) | 96 (16.5) |
| No | 333 (72.9) | 351 (60.4) |
| Missing | 88 (19.3) | 134 (23.1) |

**Table 2:** Brain lesion, concurrent classifications, and associated impairments of the study participants by GMFCS level; values are N (%). The 55 children without a recorded GMFCS level are not included (Total = 1,038).

| Variable | Independent<br>(I/II)<br>N=457 | Assisted<br>(III/IV/V)<br>N=581 |
|---|---|---|
| MRICS pattern |  |  |
| A, maldevelopment | 9 (2.0) | 35 (6.0) |
| B, white matter | 154 (33.7) | 212 (36.5) |
| C, gray matter | 75 (16.4) | 40 (6.9) |
| D, miscellaneous | 43 (9.4) | 73 (12.6) |
| E, normal | 24 (5.3) | 35 (6.0) |
| Missing | 152 (33.3) | 186 (32.0) |
| Lesion laterality |  |  |
| Bilateral | 165 (36.1) | 304 (52.3) |
| Left | 61 (13.3) | 13 (2.2) |
| Right | 52 (11.4) | 22 (3.8) |
| Missing | 179 (39.2) | 242 (41.7) |
| CP subtype |  |  |
| Bilateral spastic | 206 (45.1) | 459 (79.0) |
| Unilateral spastic | 203 (44.4) | 10 (1.7) |
| Dyskinetic | 15 (3.3) | 56 (9.6) |
| Ataxic | 18 (3.9) | 22 (3.8) |
| Unclassifiable | 15 (3.3) | 34 (5.9) |
| Missing | 0 (0.0) | 0 (0.0) |
| BFMF |  |  |
| Levels I/II | 397 (86.9) | 134 (23.1) |
| Levels III/IV/V | 42 (9.2) | 432 (74.4) |
| Missing | 18 (3.9) | 15 (2.6) |
| History of epilepsy |  |  |
| Yes | 121 (26.5) | 302 (52.0) |
| No | 318 (69.6) | 247 (42.5) |
| Missing | 18 (3.9) | 32 (5.5) |
| Intellectual disability |  |  |
| Grades 0/1 (IQ ≥50) | 185 (40.5) | 143 (24.6) |
| Grades 2/3/4 (IQ <50) | 78 (17.1) | 349 (60.1) |
| Missing | 194 (42.5) | 89 (15.3) |

### 3.2 The learned causal structure

Figure 2 shows the consensus DAG learned on all 1,093 children, with 26 arcs among 29 variables (Supplementary Table S1) at the data-driven inclusion threshold of 0.50 [20]. GMFCS had two parents, CP subtype and BFMF (both arc strengths of 1.00), which formed its Markov blanket and mediated every upstream effect on GMFCS. Although the constraints permitted arcs from every earlier stage into GMFCS, none was learned from a perinatal variable.

**Figure 2.**
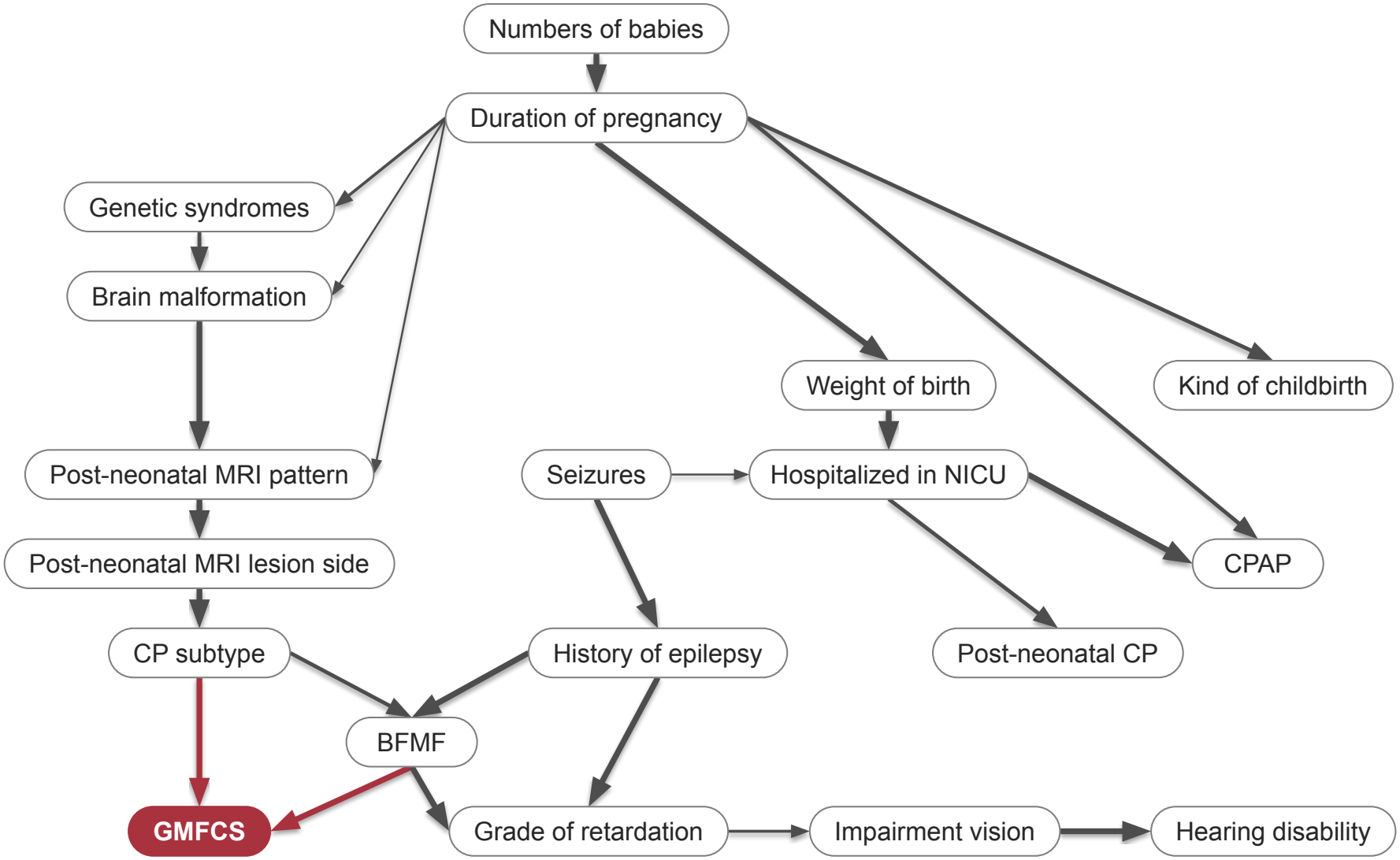
Consensus causal DAG for GMFCS. Consensus causal DAG learned on all 1,093 children, pooled across 15 imputed datasets with 200 bootstrap samples each. Variables without arcs connected to the main graph are erased. Arc width is proportional to arc strength.

Effects of early-life factors followed two paths. The first (main) path converged on the brain lesion. Gestational age and brain malformation were the parents of the neuro-imaging pattern, and genetic syndromes were linked to brain malformation. The neuro-imaging pattern then reached GMFCS through lesion laterality and CP subtype, each with a single parent (arc strengths 0.98 and 0.99, respectively). The second path ran from neonatal seizures through epilepsy history to BFMF (both with arc strength of 0.97).

Three groups of variables had no directed path to GMFCS: (i) a perinatal cluster (mode of delivery, birth weight, NICU admission, ventilatory support, and post-neonatally acquired CP), (ii) the associated impairments downstream of BFMF (intellectual disability grade and visual and hearing impairment), and (iii) the timing variables (year of birth, age at diagnosis, and age at last MRI). Seven variables had no arcs: sex, maternal age group, previous successful pregnancies, season of birth, number of imaging tests, reporting center, and residence in Attica or elsewhere, suggesting no detectable dependence on where children were registered or lived. Variables disconnected from the main graph are omitted from Figure 2.

### 3.3 Predictive performance

Table 3 and Figure 3 show the predictive performance of the causal BN in 10-fold cross-validation. The causal BN reached a mean ROC AUC of 0.90 (95% CI 0.89–0.92) and an accuracy of 0.84 (0.81–0.86). Performance was stable across folds, with standard deviations between 0.02 and 0.04 for every metric and all 95% CIs narrower than 0.07, so the estimates do not depend on a single split.

**Table 3:** Predictive performance in 10-fold cross-validation, shown as mean ± standard deviation across folds, with 95% CIs (t-distribution). The best value for each metric is in bold.

| Metric | Logistic regress. | SVM | Causal BN |
|---|---|---|---|
| Sensitivity | 0.82 ± 0.05 | **0.85 ± 0.04** | 0.75 ± 0.04 |
| 95% CI | 0.78–0.85 | 0.82–0.89 | 0.72–0.78 |
| Specificity | 0.87 ± 0.05 | 0.79 ± 0.10 | **0.94 ± 0.04** |
| 95% CI | 0.83–0.91 | 0.72–0.86 | 0.92–0.97 |
| Accuracy | **0.84 ± 0.03** | 0.83 ± 0.04 | **0.84 ± 0.03** |
| 95% CI | 0.81–0.86 | 0.80–0.85 | 0.81–0.86 |
| ROC AUC | **0.92 ± 0.02** | **0.92 ± 0.02** | 0.90 ± 0.02 |
| 95% CI | 0.91–0.93 | 0.91–0.93 | 0.89–0.92 |

**Figure 3.**
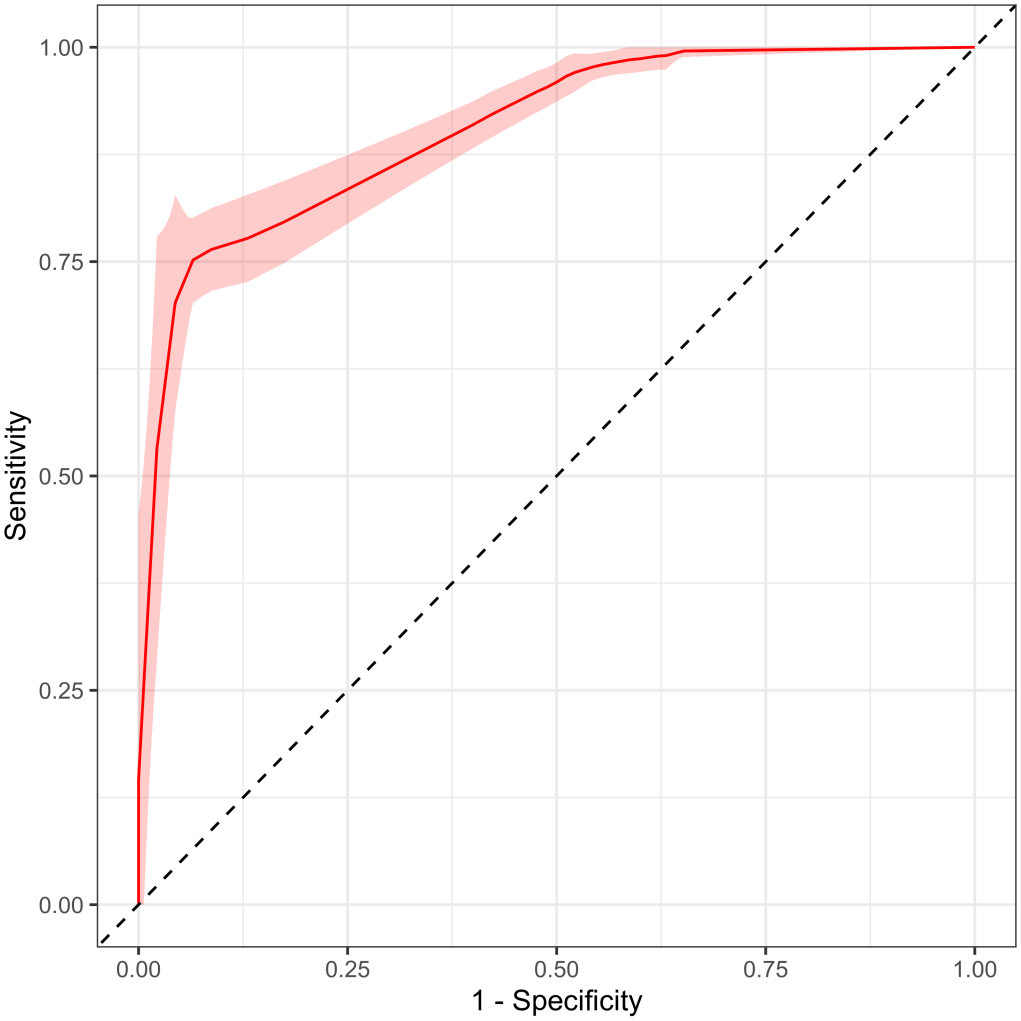
Cross-validated ROC curve of the causal BN. Mean ROC curve across the 10 cross-validation folds. The shaded band shows ±1 standard deviation of sensitivity across folds. Mean AUC: 0.90 (95% CI 0.89-0.92).

For comparison, logistic regression and an SVM, trained on the same variables, folds, and imputations, both reached an AUC of 0.92, with accuracies of 0.84 and 0.83, respectively. The causal BN was therefore comparable in both metrics, with overlapping intervals, and showed higher specificity (0.94 versus 0.87 and 0.79) and lower sensitivity (0.75 versus 0.82 and 0.85). Its predictions came from the two parents of GMFCS, through which the effects of all upstream variables were mediated.

### 3.4 Quantified effects along the causal paths to GMFCS

Figure 4 shows the interventional odds ratios (ORs) for assisted ambulation, with p-values adjusted by the Benjamini–Yekutieli (BY) method (Section 5.10). ORs above 1 indicate higher odds of needing assistance, and ORs below 1 lower odds, relative to the reference category. The two parents of GMFCS, BFMF and CP subtype, had the largest effects. Subsequently, the largest effect was identified for BFMF levels III/IV/V (OR 9.78, 95% CI 6.78-14.11, BY-adjusted *p* = 9.8 *×* 10^−32^). Unilateral spastic CP strongly reduced the odds relative to bilateral spastic CP (OR 0.027, 0.012-0.061, BY-adjusted *p* = 1.1 *×* 10^−16^), while the ataxic, dyskinetic, and unclassifiable subtypes were not significant after adjustment. As BFMF and CP subtype are recorded alongside GMFCS, these ORs quantify their known association with gross motor function [5, 7], with the direction of their arcs fixed by design (Section 5.7). Both classifications also mediate the effects of all upstream variables, quantified below. History of epilepsy and neonatal seizures were not significant after adjustment. Unilateral lesions reduced the odds of assisted ambulation compared with bilateral lesions (left-sided OR 0.18, 0.10-0.32, BY-adjusted *p* = 2.4 *×* 10^−7^, and right-sided OR 0.21, 0.13-0.32, BY-adjusted *p* = 3.4 *×* 10^−10^) [7]. This effect acts through CP subtype, as a left- or right-sided lesion strongly raised the odds of unilateral rather than bilateral spastic CP (OR 38.70, BY-adjusted *p* = 3.4 *×* 10^−9^, and OR 29.19, BY-adjusted *p* = 7.4 *×* 10^−14^, Figure 5).

**Figure 4.**
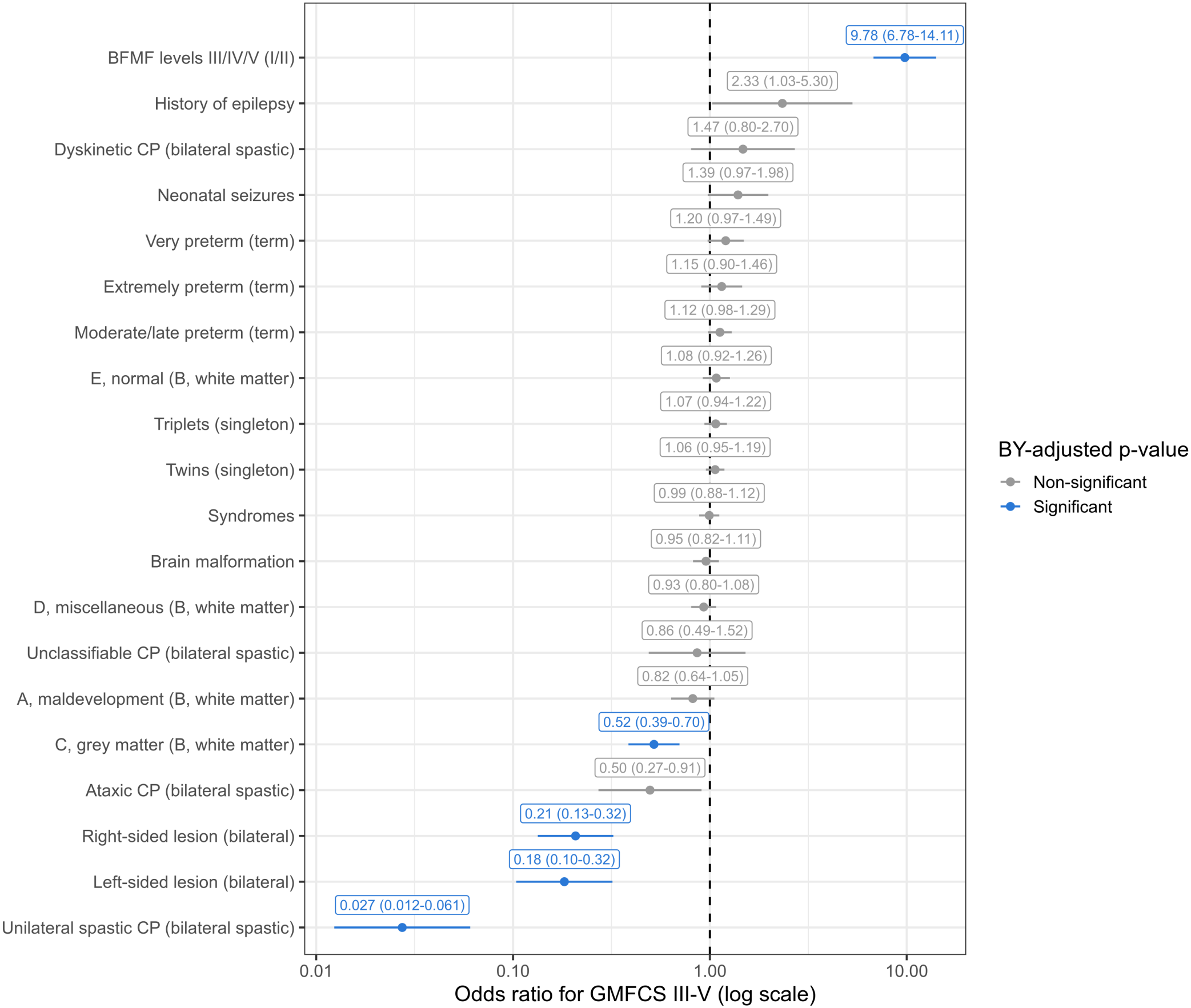
Interventional ORs for assisted ambulation. Points show pooled ORs for GMFCS III-V and lines show their 95% bootstrap CIs, on a log scale, with the dashed line at an OR of 1. Blue marks comparisons significant after BY adjustment, and all comparisons in gray had a BY-adjusted p-value of 1.00. Variables without a directed path to GMFCS have an OR of 1 by construction and are not shown. Reference categories in parentheses.

**Figure 5.**
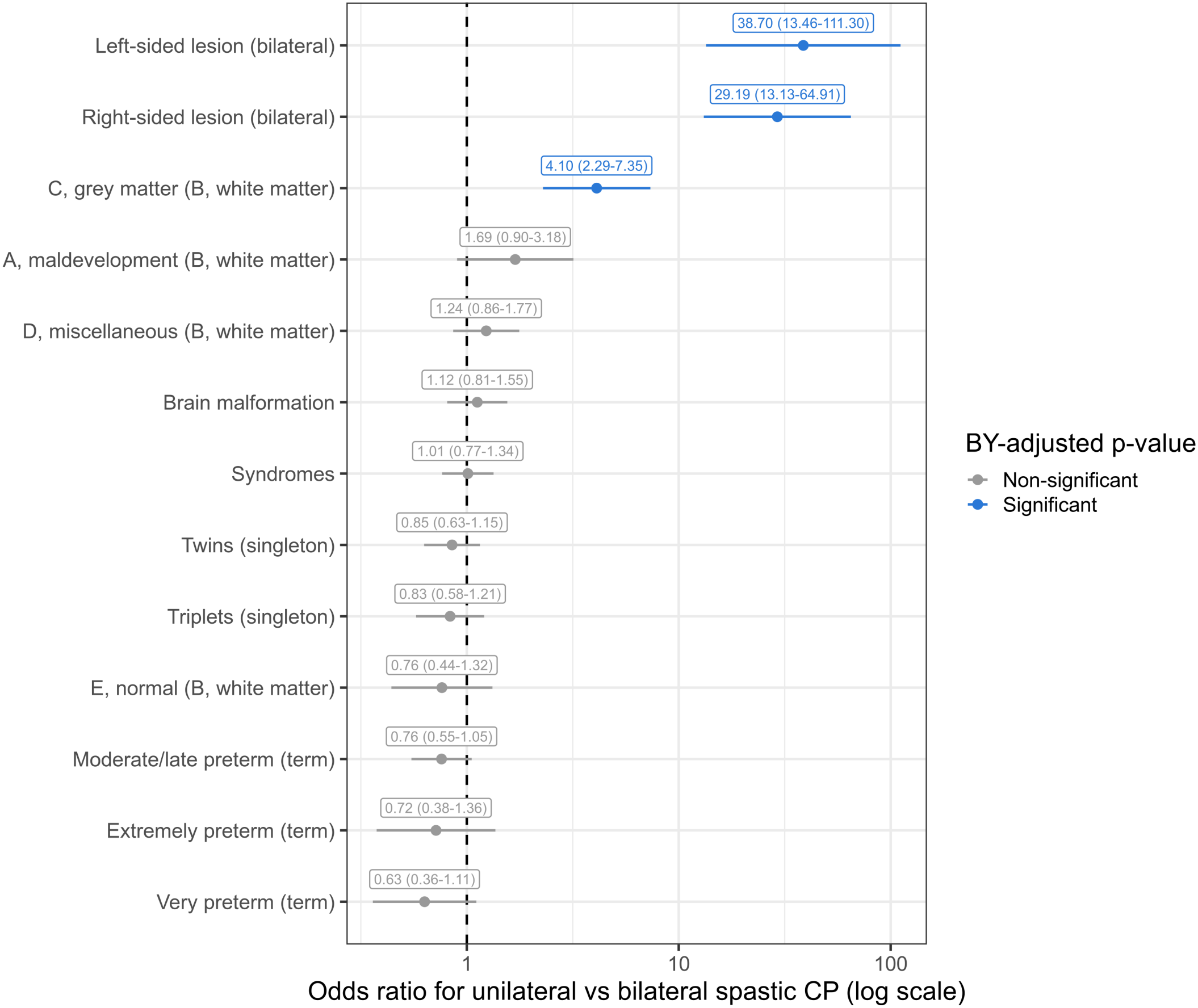
Interventional ORs for unilateral versus bilateral spastic CP. Points show pooled ORs, and lines show their 95% bootstrap CIs, on a log scale, with the dashed line at an OR of 1. Blue marks comparisons significant after BY adjustment, and all comparisons in gray had a BY-adjusted p-value of 1.00. Comparisons not shown, including those for the other CP subtypes, were not significant after adjustment. Reference categories in parentheses.

Among neuro-imaging patterns, predominant gray matter injury (MRICS C) relative to white matter injury (MRICS B) lowered the odds of assisted ambulation (OR 0.52, 0.39-0.70, BY-adjusted *p* = 0.001), while maldevelopment (MRICS A), miscellaneous changes (MRICS D), and normal imaging (MRICS E) were not significant after adjustment. This effect acted through lesion laterality and CP subtype, as MRICS C raised the odds of unilateral rather than bilateral spastic CP (OR 4.10, 2.29-7.35, BY-adjusted *p* = 4.2 *×* 10^−4^, Figure 5).

At the same time, the other patterns were not significant. In our cohort, 61% of MRICS C lesions were unilateral, compared with 50% in population-based SCPE data, where gray and white matter injury showed similar GMFCS distributions [7], illustrating how the strength of a causal path can differ between registries.

Perinatal variables, including preterm birth and multiple birth, had no significant effect on GMFCS or CP subtype after adjustment (Figures 4 and 5, Supplementary Tables S2 and S3). The remaining variables had no directed path to GMFCS in the consensus DAG, so their ORs were 1 by construction, up to sampling error (0.99–1.01, all BY-adjusted *p* = 1.00). Some still had wide CIs, such as intellectual disability grade (0.49–2.05) and ventilatory support (0.71–1.41), because a path to GMFCS appeared in a subset of the bootstrap structures.

### 3.5 Qualitative evaluation by pediatric neurologists

Two pediatric neurologists, AP (head of the Greek CP registry, more than 40 years of clinical experience, and 12 as an SCPE member) and MB (10 years of clinical experience), reviewed the consensus DAG and the interventional results based on their expertise and CP literature [7, 8, 9, 10, 24, 25, 26]. Both agreed that the network and the measured effects were consistent with clinical knowledge of CP. Their review yielded two clinical interpretations (a, b) and two recommendations for registry data collection (c, d):

#### a. Quantifying clinical relationships

The relationships recovered by the network are already recognized clinically, such as the association of GMFCS with BFMF and CP subtype, and the link between unilateral lesions, unilateral spastic CP, and independent walking. The clinical reviewers saw the added value in measuring these relationships, as the network estimates the magnitude and uncertainty of each step along a path. For example, gray matter injury, relative to white matter injury, raised the odds of unilateral rather than bilateral spastic CP (OR 4.10) and lowered the odds of assisted ambulation overall (OR 0.52). They also noted that repeating these measurements in other SCPE registries could show which causal paths generalize and which are registry-specific, such as the proportion of unilateral lesions among gray matter injuries, 61% in our cohort compared with 50% in pooled population-based SCPE data [7].

#### b. Childhood impairments as co-manifestations

The arcs linking epilepsy, bimanual function, intellectual disability, and visual and hearing impairment are better read as co-manifestations of lesion extent than as sequential causation, as the registry records no timing for these impairments and their arc directions were learned within the same stage.

#### c. Completeness of the most informative fields

Lesion laterality and the neuro-imaging pattern carry the effects of early-life factors, such as gestational age and brain malformation, to GMFCS. Apart from BFMF and CP subtype, they were the only variables with significant effects on GMFCS. They also had the highest missingness (41.6% and 33.9%, respectively), which reduces the precision of estimates along this main path. The clinical reviewers therefore identified complete post-neonatal imaging records and systematic recording of MRICS subclasses, both already part of the SCPE form but incompletely recorded in our registry, as the most valuable improvements to registry quality. Variables describing the neonatal state are also recorded, but they exceeded the 50% missingness threshold and could not be analyzed.

#### d. Toward an extended SCPE data collection

Variables with plausible roles in the modeled pathways were recorded too sparsely for inclusion, such as the type of assisted reproduction (upstream of multiple birth) and the Manual Ability Classification System (MACS, complementary to BFMF) [27]. The clinical reviewers recommended their systematic recording, along with extending registry data collection to biological and genetic factors, which are increasingly implicated in CP etiology [14, 24, 28].

## 4 Discussion

In this study, we present a causal model that quantifies the direct and mediated paths to gross motor function in children with CP, learned from a population-based registry that follows SCPE protocols. To our knowledge, it is the first data-driven causal model of ambulation severity within the CP diagnosis. The causal Bayesian network classified independent versus assisted ambulation with accuracy and area under the curve comparable to those of logistic regression and a support vector machine, with higher specificity but lower sensitivity. Unlike these baselines, which are fitted only to predict GMFCS, our method models the joint distribution of all variables under causal constraints, so it predicts GMFCS while also identifying the paths through which each variable affects it, and enables interventional analysis across all variables. In the learned structure, BFMF and CP subtype formed the Markov blanket of GMFCS and mediated every upstream effect on it. Paths from early-life factors converged on the brain lesion and CP subtype, and neonatal seizures reached GMFCS through epilepsy history and BFMF. The largest effects came from BFMF and CP subtype, quantifying their known association with gross motor function. Along the mediated paths, unilateral lesions and gray matter injury lowered the odds of assisted ambulation through CP subtype, whereas perinatal factors, neonatal seizures, and epilepsy did not.

Earlier computational work on CP outcomes, including motor function, intellectual disability, and CP risk, has been predictive and cannot separate variables that act on an outcome from those that only covary with it [11, 12, 29, 30]. Our model instead learns causal structure from registry data under general temporal constraints. Its scope is limited to recorded variables, whereas the expert-consensus CP-DAG of CP etiology specifies its arcs from clinical knowledge, including pathways beyond registry records, but has not yet been parameterized or tested against data [14]. The two approaches therefore address different questions from different sources of evidence. Both types of graph can be fitted to data, evaluated on held-out folds, and used to estimate path strengths. Ours differs in that its confidence intervals also include uncertainty in which arcs are present, because the structure is re-learned in each bootstrap sample, and the structure can be updated as registry populations grow or change.

Methodologically, this work extends causal discovery with consensus graphs, previously applied to large, complete nationwide US health records [17], to a mid-sized clinical registry with structured missingness (11.6% overall and up to 41.6% in single fields, Supplementary Figures S1 and S2). Combining multiple imputation with bootstrap model averaging handled this missingness within causal discovery itself [20, 22], and relearning the structure in each bootstrap sample yielded confidence intervals that account for uncertainty in imputation, parameters, and structure.

The causal graph also clarifies the source of the predictive signal. BFMF and CP subtype, the Markov blanket of GMFCS, render it conditionally independent of all other variables, so the classification of ambulation depends on these two parents, and every upstream variable contributes to it only through them. Consistent with this, baselines using all 28 variables gained little over the two parents (area under the curve 0.92 versus 0.90). Both parents are recorded alongside GMFCS, and BFMF alone was strongly associated with it (Cramér’s V = 0.70). With the direction of their arcs fixed by the sink constraint, which prohibited arcs out of GMFCS (Section 5.8), the predictive performance and their odds ratios quantify the known association between these classifications, rather than early prognosis. The interventional analysis extends beyond classification by quantifying the mediated paths through which the brain lesion and early-life factors act on

GMFCS. Variables with no directed path to GMFCS have an odds ratio of one by construction, even when their frequency differs between the two groups. For example, NICU admission was more common among children needing assistance (79.2% versus 70.5% of independently ambulant children) but had no path to GMFCS. The odds ratios therefore measure how intervening on each factor shifts motor outcome across the registry population, which differs from how informative the factor is for classification.

The learned structure and its effects are largely consistent with clinical knowledge of CP, and the model adds their magnitudes in the Greek registry. The strong effect of lesion laterality through CP subtype agrees with population-based evidence that unilateral lesions carry much lower motor severity than bilateral ones across all abnormal MRICS patterns, which may reflect reorganization and compensation by the unaffected hemisphere [7]. The model also identified a registry-specific effect: gray matter injury lowered the odds of assisted ambulation relative to white matter injury (odds ratio 0.52), reflecting the higher share of unilateral gray matter lesions in our cohort (61% versus 50% in pooled SCPE data), whereas the two patterns showed similar GMFCS distributions in pooled SCPE data [7]. Because the MRICS pattern reaches GMFCS only through laterality and CP subtype, the structure cannot represent the greater severity of bilateral gray matter lesions, which in our data required assistance more often than bilateral white matter lesions (77% of 43 versus 62% of 294), as in population-based SCPE data [7]. Several perinatal arcs align with the expert-consensus CP-DAG, including multiple birth to gestational age, gestational age to birth weight, and gestational age to lesion pattern [14]. The arc from neonatal seizures to epilepsy history agrees with meta-analytic and population-based evidence that neonatal seizures are a strong risk factor for epilepsy in CP [9, 10].

Several directions follow. First, the framework can be applied to any registry using SCPE classifications, to examine which causal paths generalize and which are registry-specific, and to validate the structure externally. Pooled multi-cohort data would also provide the sample size to model sparsely recorded variables, GMFCS at its five original levels, and early prognosis of GMFCS from perinatal, neonatal, and imaging variables alone [17]. Second, as the clinical reviewers recommended, registries could record variables with plausible roles in the modeled pathways, such as the type of assisted reproduction and MACS [27], together with biological and genetic factors increasingly implicated in CP etiology [14, 28]. Linkage to population-based birth cohorts that include children without CP would further allow the paths of the CP-DAG to be measured from data. Third, large language models could classify the free-text MRICS subclasses, allowing the model to separate lesion types within each pattern, provided their outputs are validated [31, 32]. The code for structure learning, evaluation, and causal inference is publicly available, so the framework can be applied to other registries without sharing our data.

A strength of this study is its population-based data, collected from 17 reporting centers across Attica under the SCPE protocol, which makes the estimates directly comparable with other SCPE registries. The following limitations should be considered when interpreting these findings. First, the model was developed on a single registry from one metropolitan area, with internal cross-validation only, so which path strengths are shared across registries remains untested. Since SCPE registries share a protocol, differences between registries would likely reflect differences between their populations, provided cases are ascertained and variables recorded comparably. Second, imaging variables were often missing in blocks, so imputation assigned imaging findings to some children without a recorded MRI. Intellectual disability grade was also missing more often among independently ambulant children (42.5% versus 15.3%), so the missing-at-random assumption may not hold. Third, arc directions within a stage were learned from the data, so some, such as those linking gestational age with genetic syndromes and brain malformation, may not follow the biological sequence. Fourth, MRICS subclasses were recorded only as free text, so the effect of each pattern averages over its lesion types. Fifth, as in any observational study, causal interpretation assumes no unmeasured confounding (Section 5.7), and variables such as lesion extent, a likely common cause of epilepsy and motor severity [9, 10], were not recorded. Finally, the sample of 1,093 children and the conservative Benjamini–Yekutieli adjustment limit statistical power, so non-significant effects, such as those of preterm birth and epilepsy, may be real but too small to detect, and should not be read as absent. In conclusion, causal discovery on population-based, standardized registry data can quantify the paths to gross motor function in CP, turning established clinical relationships into measured, testable estimates. Applied across registries sharing SCPE classifications, our framework can reveal which of these paths generalize and which are registry-specific.

## 5 Methods

### 5.1 Data source and ethics

We obtained our data from the Greek CP registry, a population-based registry covering 17 reporting centers in Athens and a member of the SCPE network [3]. The centers comprised 6 public and private hospitals, 4 rehabilitation centers, 6 private physiotherapy centers, and 1 disability assessment committee. Children were registered by clinicians trained in cerebral palsy using the standardized SCPE data collection form (register code C31). The form records maternal and pregnancy history, delivery and neonatal course, neonatal and post-neonatal neuro-imaging, CP subtype, functional classifications, and related impairments. Based on the SCPE protocol, only children with a CP diagnosis confirmed after age 4 were included, because the clinical picture can still change in younger children. Registered children in the full dataset, before pre-processing, were born between 1981 and 2018, and data were registered between 2011 and 2024. The study was approved by the institutional review boards of the participating hospitals. Informed consent was not required because all data were anonymized before analysis, in compliance with the EU General Data Protection Regulation (2016/679), with each child identified only by a unique registry code.

### 5.2 Study population and outcome

The population of this research includes only children in the registry with a confirmed CP diagnosis based on the SCPE protocols [3]. Of the 1,246 registered children, 153 (12.3%) were excluded because more than 50% of their variables were missing, leaving 1,093 children for our study. Because the reporting centers also receive referrals from other regions of Greece, 219 children (20.0%) lived outside Attica. Residence was missing for 152 (13.9%) and was imputed.

As defined by the SCPE form, the outcome was gross motor function assessed between 4 and 6 years of age using the GMFCS [4], which ranges from level I (walking without restrictions) to level V (severely limited self-mobility even with assistive technology). Following common practice in CP registry studies [8, 7], GMFCS was binarized into independent ambulation (levels I/II) and assisted ambulation (levels III/IV/V). Of the 1,093 children, 457 (41.8%) were independently ambulant, 581 (53.2%) needed assistance, and 55 (5.0%) had no recorded level. We also used CP subtype, neuroimaging pattern, and lesion laterality as secondary outcomes to estimate effects along the lesion pathway.

### 5.3 Variable preparation

Our initial dataset comprised 67 variables. Those with more than 50% missing values were deleted, along with administrative fields (consent, form metadata, clinician identifiers) and free-text descriptions. Raw continuous measurements were discretized into ordinal variables, as the clinical team advised. Text entries were normalized and translated into English, and all responses recorded as unknown were treated as missing.

Birth weight and gestational age were discretized into different clinical classes, and CP type and bilateral or unilateral spastic CP were merged into a single subtype variable. Maternal age group, year of birth, season of birth, age at diagnosis, and residence (Attica or other region) were calculated from recorded dates and places. Reporting centers that contributed few children after the missingness filtering were grouped as private/other (12 children, 1.1%), giving nine center categories. Intellectual disability was removed as it was fully determined by intellectual disability grade (Cramér’s V = 1.00, Supplementary Figure S3). Based on the registry protocols, intellectual disability was graded based on IQ records with a clinical estimate if none was available: no impairment (*≥* 70) as 0, mild (50 - 69) as 1, moderate (20 - 49) as 2, severe (*<* 20) as 3, and moderate or severe impairment without further specification (IQ *<* 50) as 4. The final dataset included 29 discrete variables, including GMFCS, each defined by its item in the SCPE data collection form and modeled as discrete in the BN. After imputation, and to reduce the size of the conditional probability tables (CPTs), BFMF and intellectual disability grade were binarized in the same way as GMFCS: BFMF into independent (levels I/II) and assisted (levels III/IV/V) bi-manual limitation, and intellectual disability grade into mild (grades 0/1, IQ *≥* 50) and severe (grades 2/3/4, IQ *<* 50).

Overall, 11.6% of the pre-processed data matrix was missing, with the highest proportions in lesion laterality (41.6%) and neuro-imaging pattern (33.9%). Before imputation, children with a recorded GMFCS level (N = 1,038) were split into 10 folds stratified by GMFCS, so that each child with an observed outcome appeared in a test set exactly once. In each fold, 10% of these children formed the test set (N = 103–104), and the rest formed the training set. The 55 children with missing GMFCS were added to the training set only (N = 989–990), so that the test set contained only observed outcomes. Within each fold, missing values were imputed using multiple imputation by chained equations with random forests [23], generating 15 imputed datasets per fold, each after 15 iterations of chained equations (150 imputed training and test set pairs in total). Training and test rows were imputed at the same time, but test rows were excluded from the fitting of imputation models to prevent imputation leakage. Test-set GMFCS values were masked during imputation and restored afterwards. For the consensus DAG reported in Section 3 and the interventional analysis, all 1,093 children were imputed with the same procedure (15 imputed datasets, each after 15 iterations), without a train-test split.

### 5.4 Causal discovery

Causal discovery tries to identify cause–effect relationships among variables from data. BNs represent these relationships as a DAG, in which nodes are variables and arcs are probabilistic dependencies [15]. Pearl proved that with specific assumptions such as the absence of unobserved confounders, the arcs of a BN can be interpreted as causal effects of other variables [13]. Because BNs are generative models, a fitted network can be queried in any direction and intervened upon, allowing estimation of the effect of each variable on any other variable in the network, including the outcome, from observational data [13, 17].

BNs are defined over variables *X*_1_, …, *X*_*N*_ and a DAG *G* whose nodes correspond to these variables. Each arc *X*_*i*_ *→ X*_*j*_ shows that *X*_*i*_ directly causes *X*_*j*_, and indirect effects occur through directed paths from other intermediate variables. The joint distribution factorizes into the local distributions of each variable given its parents:

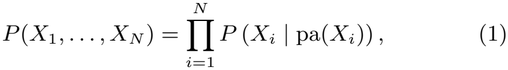

where pa(*X*_*i*_) denotes the direct causes of *X*_*i*_ in *G*.

To learn a BN, we need to identify the arcs of the DAG (structure learning) and estimate the local distributions given the learned structure (parameter learning). Both steps, as well as inference, were performed with the bnlearn R package [33].

### 5.5 Structure learning

In structure learning the DAG *G* is estimated by the data *D*, where

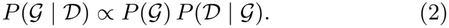

The prior *P* (*G*) captures any structural constraints, which in our case came from the developmental ordering and from fixing GMFCS as a sink node (Section 5.8). Those blacklisted arcs were removed from the search, and all other arcs were learned from the data; also, the likelihood *P* (*D* | *G*) measures how well a DAG fits the data. We used tabu search, a greedy score-based algorithm that adds, removes, or reverses one arc at a time while keeping a list of recently visited structures to avoid local optima [17, 34]. All candidate structures were scored with the Bayesian Information Criterion, which approximates log *P* (*D* | *G*) and penalizes model complexity.

To reduce variance across structures and account for imputation uncertainty, we averaged models over bootstrap samples and imputed datasets [20, 22, 23]. For each of the 15 imputed datasets, we generated 200 bootstrap samples by randomly permuting the column order in each sample so the search algorithm did not depend on variable order, and learned one DAG per sample. The resulting 3,000 networks were pooled to estimate, for each pair of variables, the arc strength (the proportion of networks containing an arc in either direction between the 2 variables) and the direction probability (the proportion of those arcs pointing in each direction) [20]. Arcs with a strength above a threshold estimated from the data were included in the consensus DAG [20], with the arc direction based on those in the bootstrapped DAGs. For the full dataset, this threshold was 0.50.

The consensus DAG reported in Section 3 was learned on all 1,093 children. For the evaluation stage (Section 5.9), the full procedure was repeated within each of the 10 folds using the training set only (N = 989–990), so that test sets were never used for structure learning or parameter estimation, to prevent leakage.

### 5.6 Parameter learning

Given the consensus DAG, each variable *X*_*i*_ is described by a conditional distribution *P* (*X*_*i*_ | pa(*X*_*i*_)), where pa(*X*_*i*_) are its direct causes (parents) in the DAG. Because all variables were discrete, these distributions are CPTs, giving one parameter for each joint assignment to *X*_*i*_ and pa(*X*_*i*_) [15]. The tables were estimated by Bayesian posterior estimation with a uniform prior matching that in the Bayesian Dirichlet equivalent and an imaginary sample size of 10, which smooths the estimates and avoids zero probabilities for rare parent configurations [33, 35]. Within each fold, parameters were estimated separately on each of the 15 imputed training sets using the consensus DAG learned on that fold, and predicted probabilities were pooled across imputations (Section 5.9).

### 5.7 Causal assumptions and evaluation strategy

Interpreting a BN causally needs specific assumptions. First, observational data only partially identify causal structure: several DAGs can encode the same conditional independencies and fit the data equally well, leaving some arc directions ambiguous [17, 36, 37]. In our study, the developmental ordering constraints fixed the direction of arcs between stages, and the sink constraint fixed the direction of arcs into GMFCS, so this ambiguity was limited to the remaining arcs within the same stage. Second, reading arcs as causal effects requires faithfulness (every independence in the data is implied by the graph structure, not from effects that cancel out) and the absence of unobserved confounders [13]. Neither assumption can be tested statistically. Third, a static DAG cannot represent cyclic relationships, such as those that may exist among simultaneous childhood impairments. Dynamic BNs can represent such feedback by unrolling it over time, but learning them requires longitudinal data [15, 38], and the registry records these impairments without timing.

Three further assumptions are specific to our study. Multiple imputation assumes that values are missing at random given the observed variables [23], which may not be true when whole blocks of variables are missing together, as in neuro-imaging. In addition, the dataset includes only children with CP, a condition with many perinatal causes [14], so relations among perinatal variables were learned conditional on the diagnosis and are not expected to reproduce population-level etiological structure [39]. Finally, we blacklisted all arcs from GMFCS to other variables and made it a sink node, assuming that motor function classification does not cause any other recorded variable. For BFMF and CP subtype, which are assessed concurrently with GMFCS, this fixes the direction of their arcs to GMFCS by design rather than estimating it from the data, so these arcs should be read as dependencies among concurrent classifications rather than as sequential causation.

To support the interpretation of our model given these assumptions, we used a multi-pronged approach: (a) the developmental ordering constraints were defined with clinicians before structure learning, (b) predictive performance was evaluated with 10-fold cross-validation and compared with standard classifiers, (c) causal interventions quantified the effect of each variable on the odds of assisted ambulation and on the secondary outcomes, with CIs that include uncertainty in the learned structure, (d) model averaging between bootstraps and imputed datasets kept only arcs that appeared consistently, and (e) two pediatric neurologists validated the DAG and the interventional results. Unlike in multi-cohort studies [17], the structure could not be validated on a different cohort yet, so predictive performance was evaluated with cross-validation within the same registry population. Because other SCPE registries use the same data collection form, the same variable definitions, constraints, and procedures can be applied.

### 5.8 Structural constraints

SCPE registry variables follow a developmental order, from maternal background through pregnancy, delivery, and the neonatal period to childhood. We encoded this order as a blacklist constraint on structure learning, with no variable being a cause of a variable from an earlier stage, and each one was assigned to one of five stages, agreed on with the clinical team:

- *Background:* sex, maternal age, previous successful pregnancies, year of birth, season of birth, and residence.
- *Pregnancy:* number of babies, syndromes, brain malformation, and gestational age.
- *Delivery:* kind of childbirth and birth weight.
- *Neonatal:* NICU admission, ventilatory support, neonatal seizures, and the brain lesion as recorded on post-neonatal MRI (MRICS pattern and lesion laterality).
- *Childhood:* GMFCS, BFMF, CP subtype, intellectual disability grade, visual and hearing impairment, epilepsy, post-neonatally acquired CP, age at diagnosis, and age at last MRI.

The number of imaging examinations and the reporting center were not assigned to any stage. Background variables could not have parents outside the background stage, and no arcs were allowed into the reporting center. Although MRI was performed after the neonatal period, most MRICS patterns show brain lesions that occurred before or around birth [6]. Thus, we placed the imaging variables in the neonatal stage, recognizing that this is an approximation and does not apply to 35 children (3.2%) with post-neonatally acquired CP. Another reason is that neonatal imaging was missing for more than 50% of the children, so post-neonatal MRI was the only available description of the lesion. In addition, all arcs from GMFCS to other variables were prohibited, making GMFCS a sink node (Section 5.7). In total, 324 arcs were prohibited. As such, arc directions between stages can only point forward in time by design, so only the strength of these arcs was learned from the data, while both the strength and direction of arcs within the same stage were learned from the data. The only exception is arcs involving GMFCS with the sink constraint, which allows arcs learned from the data to point only into GMFCS and not from it.

### 5.9 Model performance

We evaluated our model with the stratified 10-fold cross-validation described in Section 5.3. In each fold, the consensus DAG was relearned on the training set alone (N = 989–990), following the procedure in Section 5.5, and its parameters were learned on each of the fold’s 15 imputed training sets as in Section 5.6. For every test sample, the probability of assisted ambulation was computed by exact inference given all other variables, on the network fitted to the corresponding imputed dataset. Because GMFCS has no children in the DAG, this probability depends only on its parents, BFMF and CP subtype. These probabilities were then averaged across the 15 imputations, and each sample was assigned the class with the higher averaged probability. We report sensitivity, specificity, accuracy, and the ROC AUC, with assisted ambulation as the positive class (Table 3). Metrics were computed on the test set of each fold and summarized as the mean, standard deviation, and 95% CI (t-distribution, 9 degrees of freedom) across the 10 folds. ROC curves were averaged across folds by interpolating sensitivity over a common grid of false-positive rates, and are shown with *±*1 standard deviation.

As baselines, we trained a logistic regression model and an SVM on the same imputed training sets of each fold. Nominal variables were one-hot encoded, ordinal variables were encoded as integers, and all features were standardized. Hyperparameters were tuned with Optuna using five-fold stratified cross-validated accuracy on each of the fold’s 15 imputed training sets [40]. Within each fold, the configuration with the highest cross-validated accuracy across the 15 imputations was fitted separately to each of the 15 imputed training sets, and each fitted model predicted the matching imputed test set. Predicted probabilities were averaged across imputations, each sample was assigned the class with the higher averaged probability, and metrics were summarized across folds, similar to causal BN.

### 5.10 Causal inference

To quantify the effect of each variable on the odds of assisted ambulation, we used interventional analyses. Using the consensus DAG learned on all 1,093 children, parameters were estimated separately on each of the 15 full-data imputed datasets, with the same settings as in Section 5.6. For each variable, we intervened by removing all its incoming arcs and fixing its value, which gives a mutilated graph [13]. Binary variables were set to each of their two states (e.g., presence versus absence of the condition, male versus female, residence outside versus inside Attica). For variables with more than two states, the most frequent state was used as the reference, and each other state was compared with it. For each intervention, the probability of assisted ambulation was estimated by forward sampling from the mutilated network, the OR was calculated between the two interventions, and ORs were pooled across the 15 imputed datasets using the geometric mean.

With the same interventions, we also estimated the effects of the imaging variables and of prenatal and perinatal variables on CP subtype, and of genetic syndromes on the imaging variables. For each outcome, the most frequent level was the reference, and each OR compared the odds of another level against it. Exposure reference levels were defined as above.

To quantify uncertainty, within each imputed dataset we drew 30 bootstrap samples of children. In each bootstrap sample, we repeated the full structure-learning procedure in Section 5.5, with 200 resamples under the same constraints and a threshold estimated from the data. We then re-estimated the parameters on the resulting DAG and repeated all interventions, giving 450 bootstrap ORs per comparison. The standard error of each consensus-DAG log-OR was the standard deviation of its 450 bootstrap values. We report 95% Wald CIs and two-sided Wald p-values, which assume that the bootstrap log-ORs are approximately normal. P-values were adjusted for multiple testing with the BY method [41]. The 66 GMFCS comparisons and the 110 secondary-outcome comparisons were adjusted separately, and a sensitivity analysis of adjusting them together did not change significance.

Because incoming arcs are removed, these ORs are population-level causal effects under the assumptions of Section 5.7. They are total effects, combining direct and mediated paths [13]. Variables with no directed path to the outcome in the consensus DAG therefore have an OR of 1 by construction (up to forward-sampling error), although their CIs can be wide when such a path appears in some bootstrap structures. Because the bootstrap samples were drawn from all 15 imputed datasets, and the structure and parameters were relearned in each, the CIs and p-values reflect uncertainty in imputation, parameter estimation, and the learned structure.

## Data availability

The data that support the findings of this study are available from the Greek CP registry, but restrictions apply to the availability of these data, which were used under permission for the current study, and so are not publicly available. Data are, however, available from the authors upon reasonable request and with permission of the Greek CP registry.

## Code availability

The code for structure learning, evaluation, and causal inference is publicly available. https://github.com/TomusD/Causal-CP-GMFCS

## Supplementary material

**Table S1:** Arcs of the consensus DAG. Strength: proportion of the 3,000 bootstrap networks containing the arc in either direction. Direction probability: proportion of those pointing from parent to child. ^*†*^Direction fixed by the structural constraints. ^*‡*^Not shown in Figure 2 (disconnected from the main graph).

| Parent | Child | Strength | Direction probability |
|---|---|---|---|
| BFMF | GMFCS | 1.00 | 1.00<sup>†</sup> |
| BFMF | Grade of retardation | 1.00 | 0.56 |
| Brain malformation | Post-neonatal MRI pattern | 1.00 | 1.00<sup>†</sup> |
| <sup>‡</sup>CP diagnosis age groups | Chronological age of last MRI | 0.70 | 1.00 |
| CP subtype | BFMF | 0.82 | 0.93 |
| CP subtype | GMFCS | 1.00 | 1.00<sup>†</sup> |
| Duration of pregnancy | Brain malformation | 0.53 | 0.68 |
| Duration of pregnancy | CPAP | 0.80 | 1.00<sup>†</sup> |
| Duration of pregnancy | Genetic syndromes | 0.74 | 0.62 |
| Duration of pregnancy | Kind of childbirth | 0.83 | 1.00<sup>†</sup> |
| Duration of pregnancy | Post-neonatal MRI pattern | 0.58 | 1.00<sup>†</sup> |
| Duration of pregnancy | Weight of birth | 1.00 | 1.00<sup>†</sup> |
| Genetic syndromes | Brain malformation | 0.75 | 0.60 |
| Grade of retardation | Impairment vision | 0.69 | 0.99 |
| History of epilepsy | BFMF | 0.97 | 0.64 |
| History of epilepsy | Grade of retardation | 0.99 | 0.63 |
| Hospitalized in NICU | CPAP | 1.00 | 0.60 |
| Hospitalized in NICU | Post-neonatal CP | 0.82 | 1.00<sup>†</sup> |
| Impairment vision | Hearing disability | 0.98 | 0.93 |
| Numbers of babies | Duration of pregnancy | 1.00 | 0.55 |
| Post-neonatal MRI lesion side | CP subtype | 0.99 | 1.00<sup>†</sup> |
| Post-neonatal MRI pattern | Post-neonatal MRI lesion side | 0.98 | 1.00 |
| Seizures | History of epilepsy | 0.97 | 1.00<sup>†</sup> |
| Seizures | Hospitalized in NICU | 0.66 | 0.72 |
| Weight of birth | Hospitalized in NICU | 0.92 | 1.00<sup>†</sup> |
| <sup>‡</sup>Year of birth | CP diagnosis age groups | 1.00 | 1.00<sup>†</sup> |

**Table S2:** Interventional ORs for assisted ambulation, with 95% bootstrap CIs and unadjusted and BY-adjusted p-values. Binary variables compare presence with absence.

| Comparison | OR | 95% CI | p | BY-adjusted p |
|---|---|---|---|---|
| Male vs female | 1.00 | 0.99–1.02 | 0.65 | 1.00 |
| NICU admission | 1.00 | 0.77–1.31 | 0.99 | 1.00 |
| CPAP | 1.00 | 0.71–1.41 | 0.99 | 1.00 |
| Neonatal seizures | 1.39 | 0.97–1.98 | 0.07 | 1.00 |
| Post-neonatal CP | 1.00 | 0.98–1.02 | 0.96 | 1.00 |
| BFMF III/IV/V vs I/II | 9.78 | 6.78–14.11 | 3.1 × 10<sup>-34</sup> | 9.8 × 10<sup>-32</sup> |
| Visual impairment | 1.00 | 0.98–1.02 | 0.95 | 1.00 |
| Hearing impairment | 1.00 | 0.98–1.02 | 0.93 | 1.00 |
| Intellectual disability 2/3/4 vs 0/1 | 1.00 | 0.49–2.05 | 1.00 | 1.00 |
| Epilepsy | 2.33 | 1.03–5.30 | 0.04 | 1.00 |
| Brain malformation | 0.95 | 0.82–1.11 | 0.55 | 1.00 |
| Genetic syndromes | 0.99 | 0.88–1.12 | 0.90 | 1.00 |
| Outside vs inside Attica | 1.00 | 0.98–1.03 | 0.95 | 1.00 |
| Previous pregnancies 1 vs 0 | 1.00 | 0.98–1.02 | 0.81 | 1.00 |
| Previous pregnancies 2 vs 0 | 1.00 | 0.97–1.02 | 0.77 | 1.00 |
| Previous pregnancies 3 vs 0 | 1.00 | 0.98–1.02 | 0.94 | 1.00 |
| Planned vs emergency C-section | 1.00 | 0.98–1.02 | 0.83 | 1.00 |
| Unspecified vs emergency C-section | 1.00 | 0.98–1.02 | 0.80 | 1.00 |
| Vaginal vs emergency C-section | 1.00 | 0.98–1.02 | 0.84 | 1.00 |
| Twins vs singleton | 1.06 | 0.95–1.19 | 0.27 | 1.00 |
| Triplets vs singleton | 1.07 | 0.94–1.22 | 0.31 | 1.00 |
| Imaging tests none vs once | 1.00 | 0.98–1.02 | 0.92 | 1.00 |
| Imaging tests twice vs once | 1.00 | 0.98–1.02 | 0.89 | 1.00 |
| MRICS A vs B | 0.82 | 0.64–1.05 | 0.12 | 1.00 |
| MRICS C vs B | 0.52 | 0.39–0.70 | 1.7 × 10<sup>-5</sup> | 0.001 |
| MRICS D vs B | 0.93 | 0.80–1.08 | 0.33 | 1.00 |
| MRICS E vs B | 1.08 | 0.92–1.26 | 0.35 | 1.00 |
| Left vs bilateral lesion | 0.18 | 0.10–0.32 | 3.0 × 10<sup>-9</sup> | 2.4 × 10<sup>-7</sup> |
| Right vs bilateral lesion | 0.21 | 0.13–0.32 | 3.2 × 10<sup>-12</sup> | 3.4 × 10<sup>-10</sup> |
| Center Attikon vs Penteli | 1.00 | 0.95–1.05 | 0.90 | 1.00 |
| Center Agia Sofia vs Penteli | 1.00 | 0.96–1.03 | 0.86 | 1.00 |
| Center ELEPAP vs Penteli | 1.00 | 0.96–1.03 | 0.87 | 1.00 |
| Center EPS vs Penteli | 1.00 | 0.87–1.14 | 0.96 | 1.00 |
| Center Iaso vs Penteli | 1.00 | 0.89–1.12 | 0.98 | 1.00 |
| Center private/other vs Penteli | 1.00 | 0.89–1.12 | 0.94 | 1.00 |
| Center KEPPA vs Penteli | 1.00 | 0.93–1.07 | 0.95 | 1.00 |
| Center Aglaia Kyriakou vs Penteli | 1.00 | 0.93–1.07 | 0.95 | 1.00 |
| Birth weight <1000 vs ≥2500 g | 1.00 | 0.79–1.26 | 0.99 | 1.00 |
| Birth weight 1000–1499 vs ≥2500 g | 1.00 | 0.78–1.27 | 0.99 | 1.00 |
| Birth weight 1500–2499 vs ≥2500 g | 1.00 | 0.81–1.24 | 1.00 | 1.00 |
| Gestation <28 vs ≥37 weeks | 1.15 | 0.90–1.46 | 0.26 | 1.00 |
| Gestation 28–31 vs ≥37 weeks | 1.20 | 0.97–1.49 | 0.09 | 1.00 |
| Gestation 32–36 vs ≥37 weeks | 1.12 | 0.98–1.29 | 0.10 | 1.00 |
| Last MRI 13–24 vs ≤12 months | 1.01 | 0.99–1.02 | 0.52 | 1.00 |
| Last MRI 25–60 vs ≤12 months | 1.00 | 0.98–1.02 | 0.91 | 1.00 |
| Last MRI 61–120 vs ≤12 months | 1.00 | 0.98–1.02 | 0.91 | 1.00 |
| Last MRI >120 vs ≤12 months | 1.00 | 0.98–1.02 | 0.83 | 1.00 |
| Ataxic vs bilateral spastic CP | 0.50 | 0.27–0.91 | 0.02 | 1.00 |
| Dyskinetic vs bilateral spastic CP | 1.47 | 0.80–2.70 | 0.21 | 1.00 |
| Unilateral vs bilateral spastic CP | 0.027 | 0.012–0.061 | 7.1 × 10<sup>-19</sup> | 1.1 × 10<sup>-16</sup> |
| Unclassifiable vs bilateral spastic CP | 0.86 | 0.49–1.52 | 0.60 | 1.00 |
| Maternal age <24 vs 30–35 | 1.00 | 0.98–1.02 | 0.82 | 1.00 |
| Maternal age 23–30 vs 30–35 | 1.00 | 0.98–1.02 | 0.96 | 1.00 |
| Maternal age 35–40 vs 30–35 | 1.00 | 0.98–1.02 | 0.90 | 1.00 |
| Maternal age 40+ vs 30–35 | 1.00 | 0.98–1.02 | 0.95 | 1.00 |
| Birth year pre-2000s vs 2004–2009 | 1.00 | 0.98–1.02 | 0.93 | 1.00 |
| Birth year 1999–2004 vs 2004–2009 | 1.00 | 0.98–1.02 | 1.00 | 1.00 |
| Birth year 2010s vs 2004–2009 | 1.00 | 0.98–1.02 | 0.96 | 1.00 |
| Autumn vs summer birth | 1.00 | 0.98–1.02 | 0.90 | 1.00 |
| Spring vs summer birth | 1.00 | 0.98–1.02 | 0.93 | 1.00 |
| Winter vs summer birth | 1.00 | 0.98–1.02 | 0.94 | 1.00 |
| Diagnosis age 0–4 vs 9–10 | 1.00 | 0.98–1.02 | 1.00 | 1.00 |
| Diagnosis age 5–8 vs 9–10 | 1.00 | 0.98–1.02 | 0.97 | 1.00 |
| Diagnosis age 11–13 vs 9–10 | 1.00 | 0.98–1.02 | 0.95 | 1.00 |
| Diagnosis age 14–16 vs 9–10 | 1.00 | 0.98–1.02 | 0.93 | 1.00 |
| Diagnosis age 17+ vs 9–10 | 1.00 | 0.98–1.02 | 0.79 | 1.00 |

**Table S3:** Interventional ORs for the secondary outcomes, with 95% bootstrap CIs and unadjusted and BY-adjusted p-values. Outcome reference categories are bilateral spastic CP, MRICS B, or a bilateral lesion. Binary variables compare presence with absence.

| Exposure | Outcome | OR | 95% CI | p | BY-adjusted p |
|---|---|---|---|---|---|
| MRICS A vs B | Ataxic | 1.02 | 0.31–3.37 | 0.97 | 1.00 |
|  | Dyskinetic | 1.12 | 0.78–1.60 | 0.54 | 1.00 |
|  | Unilateral spastic | 1.69 | 0.90–3.18 | 0.10 | 1.00 |
|  | Unclassifiable | 1.03 | 0.57–1.85 | 0.92 | 1.00 |
| MRICS C vs B | Ataxic | 1.23 | 0.68–2.22 | 0.49 | 1.00 |
|  | Dyskinetic | 1.40 | 0.56–3.50 | 0.48 | 1.00 |
|  | Unilateral spastic | 4.10 | 2.29–7.35 | 2.2 × 10<sup>−6</sup> | 4.2 × 10<sup>−4</sup> |
|  | Unclassifiable | 1.31 | 0.82–2.09 | 0.25 | 1.00 |
| MRICS D vs B | Ataxic | 1.01 | 0.28–3.60 | 0.99 | 1.00 |
|  | Dyskinetic | 1.03 | 0.43–2.48 | 0.94 | 1.00 |
|  | Unilateral spastic | 1.24 | 0.86–1.77 | 0.25 | 1.00 |
|  | Unclassifiable | 1.03 | 0.53–2.00 | 0.94 | 1.00 |
| MRICS E vs B | Ataxic | 0.98 | 0.22–4.37 | 0.98 | 1.00 |
|  | Dyskinetic | 0.97 | 0.34–2.80 | 0.95 | 1.00 |
|  | Unilateral spastic | 0.76 | 0.44–1.32 | 0.33 | 1.00 |
|  | Unclassifiable | 0.99 | 0.40–2.44 | 0.97 | 1.00 |
| Left vs bilateral lesion | Ataxic | 2.98 | 0.68–13.06 | 0.15 | 1.00 |
|  | Dyskinetic | 2.83 | 0.73–10.99 | 0.13 | 1.00 |
|  | Unilateral spastic | 38.70 | 13.46–111.30 | 1.2 × 10<sup>−11</sup> | 3.4 × 10<sup>−9</sup> |
|  | Unclassifiable | 3.56 | 1.07–11.87 | 0.04 | 1.00 |
| Right vs bilateral lesion | Ataxic | 1.02 | 0.20–5.15 | 0.98 | 1.00 |
|  | Dyskinetic | 3.69 | 1.29–10.59 | 0.02 | 1.00 |
|  | Unilateral spastic | 29.19 | 13.13–64.91 | 1.3 × 10<sup>−16</sup> | 7.4 × 10<sup>−14</sup> |
|  | Unclassifiable | 1.30 | 0.30–5.73 | 0.72 | 1.00 |
| Genetic syndromes | MRICS A | 3.70 | 0.76–17.96 | 0.10 | 1.00 |
|  | MRICS C | 0.97 | 0.65–1.45 | 0.88 | 1.00 |
|  | MRICS D | 1.16 | 0.75–1.81 | 0.51 | 1.00 |
|  | MRICS E | 1.00 | 0.64–1.55 | 1.00 | 1.00 |
|  | Left lesion | 0.96 | 0.81–1.13 | 0.59 | 1.00 |
|  | Right lesion | 1.10 | 0.91–1.34 | 0.33 | 1.00 |
| Maternal age <24 vs 30–35 | Ataxic | 0.99 | 0.93–1.04 | 0.65 | 1.00 |
|  | Dyskinetic | 1.00 | 0.96–1.04 | 0.85 | 1.00 |
|  | Unilateral spastic | 1.00 | 0.96–1.03 | 0.82 | 1.00 |
|  | Unclassifiable | 0.99 | 0.95–1.04 | 0.76 | 1.00 |
| Maternal age 23–30 vs 30–35 | Ataxic | 0.99 | 0.94–1.04 | 0.68 | 1.00 |
|  | Dyskinetic | 1.00 | 0.96–1.04 | 0.98 | 1.00 |
|  | Unilateral spastic | 1.00 | 0.97–1.02 | 0.90 | 1.00 |
|  | Unclassifiable | 0.99 | 0.96–1.03 | 0.78 | 1.00 |
| Maternal age 35–40 vs 30–35 | Ataxic | 1.00 | 0.95–1.06 | 0.85 | 1.00 |
|  | Dyskinetic | 1.00 | 0.96–1.04 | 0.98 | 1.00 |
|  | Unilateral spastic | 1.00 | 0.97–1.03 | 0.94 | 1.00 |
|  | Unclassifiable | 1.01 | 0.97–1.05 | 0.77 | 1.00 |
| Maternal age 40+ vs 30–35 | Ataxic | 0.99 | 0.95–1.04 | 0.73 | 1.00 |
|  | Dyskinetic | 1.00 | 0.97–1.04 | 0.86 | 1.00 |
|  | Unilateral spastic | 1.00 | 0.97–1.02 | 0.76 | 1.00 |
|  | Unclassifiable | 0.99 | 0.96–1.03 | 0.78 | 1.00 |
| Previous pregnancies 1 vs 0 | Ataxic | 1.00 | 0.95–1.07 | 0.87 | 1.00 |
|  | Dyskinetic | 1.01 | 0.97–1.05 | 0.73 | 1.00 |
|  | Unilateral spastic | 1.01 | 0.97–1.04 | 0.79 | 1.00 |
|  | Unclassifiable | 1.00 | 0.95–1.04 | 0.87 | 1.00 |
| Previous pregnancies 2 vs 0 | Ataxic | 1.01 | 0.93–1.09 | 0.83 | 1.00 |
|  | Dyskinetic | 1.01 | 0.96–1.06 | 0.76 | 1.00 |
|  | Unilateral spastic | 1.01 | 0.95–1.07 | 0.79 | 1.00 |
|  | Unclassifiable | 1.00 | 0.95–1.06 | 0.93 | 1.00 |
| Previous pregnancies 3 vs 0 | Ataxic | 1.00 | 0.94–1.06 | 0.99 | 1.00 |
|  | Dyskinetic | 1.00 | 0.96–1.04 | 0.99 | 1.00 |
|  | Unilateral spastic | 1.00 | 0.97–1.04 | 0.86 | 1.00 |
|  | Unclassifiable | 1.00 | 0.96–1.05 | 0.87 | 1.00 |
| Twins vs singleton | Ataxic | 0.99 | 0.66–1.49 | 0.97 | 1.00 |
|  | Dyskinetic | 0.97 | 0.80–1.18 | 0.79 | 1.00 |
|  | Unilateral spastic | 0.85 | 0.63–1.15 | 0.30 | 1.00 |
|  | Unclassifiable | 0.98 | 0.76–1.26 | 0.85 | 1.00 |
| Triplets vs singleton | Ataxic | 1.00 | 0.59–1.69 | 0.99 | 1.00 |
|  | Dyskinetic | 0.98 | 0.77–1.23 | 0.84 | 1.00 |
|  | Unilateral spastic | 0.83 | 0.58–1.21 | 0.34 | 1.00 |
|  | Unclassifiable | 0.97 | 0.72–1.33 | 0.87 | 1.00 |
| Genetic syndromes | Ataxic | 1.00 | 0.25–4.02 | 1.00 | 1.00 |
|  | Dyskinetic | 1.01 | 0.63–1.59 | 0.98 | 1.00 |
|  | Unilateral spastic | 1.01 | 0.77–1.34 | 0.94 | 1.00 |
|  | Unclassifiable | 0.99 | 0.24–4.03 | 0.98 | 1.00 |
| Brain malformation | Ataxic | 1.00 | 0.66–1.52 | 1.00 | 1.00 |
|  | Dyskinetic | 1.03 | 0.89–1.20 | 0.66 | 1.00 |
|  | Unilateral spastic | 1.12 | 0.81–1.55 | 0.49 | 1.00 |
|  | Unclassifiable | 1.00 | 0.73–1.39 | 0.98 | 1.00 |
| Gestation <28 vs ≥37 weeks | Ataxic | 0.96 | 0.24–3.81 | 0.96 | 1.00 |
|  | Dyskinetic | 0.94 | 0.50–1.75 | 0.84 | 1.00 |
|  | Unilateral spastic | 0.72 | 0.38–1.36 | 0.31 | 1.00 |
|  | Unclassifiable | 0.96 | 0.42–2.18 | 0.92 | 1.00 |
| Gestation 28–31 vs ≥37 weeks | Ataxic | 0.96 | 0.30–3.08 | 0.94 | 1.00 |
|  | Dyskinetic | 0.92 | 0.49–1.73 | 0.80 | 1.00 |
|  | Unilateral spastic | 0.63 | 0.36–1.11 | 0.11 | 1.00 |
|  | Unclassifiable | 0.94 | 0.45–1.98 | 0.88 | 1.00 |
| Gestation 32–36 vs ≥37 weeks | Ataxic | 0.97 | 0.53–1.78 | 0.93 | 1.00 |
|  | Dyskinetic | 0.95 | 0.65–1.40 | 0.80 | 1.00 |
|  | Unilateral spastic | 0.76 | 0.55–1.05 | 0.10 | 1.00 |
|  | Unclassifiable | 0.96 | 0.64–1.46 | 0.86 | 1.00 |
| Birth weight <1000 vs ≥2500 g | Ataxic | 1.00 | 0.41–2.43 | 0.99 | 1.00 |
|  | Dyskinetic | 1.00 | 0.65–1.53 | 0.99 | 1.00 |
|  | Unilateral spastic | 1.00 | 0.56–1.78 | 1.00 | 1.00 |
|  | Unclassifiable | 1.00 | 0.59–1.69 | 1.00 | 1.00 |
| Birth weight 1000–1499 vs ≥2500 g | Ataxic | 1.00 | 0.38–2.62 | 0.99 | 1.00 |
|  | Dyskinetic | 1.00 | 0.59–1.68 | 0.99 | 1.00 |
|  | Unilateral spastic | 1.00 | 0.54–1.86 | 1.00 | 1.00 |
|  | Unclassifiable | 1.00 | 0.56–1.79 | 1.00 | 1.00 |
| Birth weight 1500–2499 vs ≥2500 g | Ataxic | 0.99 | 0.49–2.02 | 0.98 | 1.00 |
|  | Dyskinetic | 1.00 | 0.65–1.53 | 0.98 | 1.00 |
|  | Unilateral spastic | 1.00 | 0.60–1.67 | 1.00 | 1.00 |
|  | Unclassifiable | 1.00 | 0.63–1.59 | 1.00 | 1.00 |
| Planned vs emergency C-section | Ataxic | 1.00 | 0.95–1.05 | 0.95 | 1.00 |
|  | Dyskinetic | 1.00 | 0.96–1.03 | 0.90 | 1.00 |
|  | Unilateral spastic | 1.00 | 0.98–1.03 | 0.74 | 1.00 |
|  | Unclassifiable | 1.00 | 0.96–1.04 | 0.99 | 1.00 |
| Unspecified vs emergency C-section | Ataxic | 1.01 | 0.96–1.06 | 0.76 | 1.00 |
|  | Dyskinetic | 1.00 | 0.97–1.04 | 0.86 | 1.00 |
|  | Unilateral spastic | 1.00 | 0.98–1.02 | 0.99 | 1.00 |
|  | Unclassifiable | 1.00 | 0.97–1.04 | 0.88 | 1.00 |
| Vaginal vs emergency C-section | Ataxic | 1.00 | 0.95–1.05 | 0.90 | 1.00 |
|  | Dyskinetic | 1.00 | 0.96–1.03 | 0.94 | 1.00 |
|  | Unilateral spastic | 1.00 | 0.98–1.02 | 0.99 | 1.00 |
|  | Unclassifiable | 1.00 | 0.96–1.04 | 0.90 | 1.00 |

**Figure S1:**
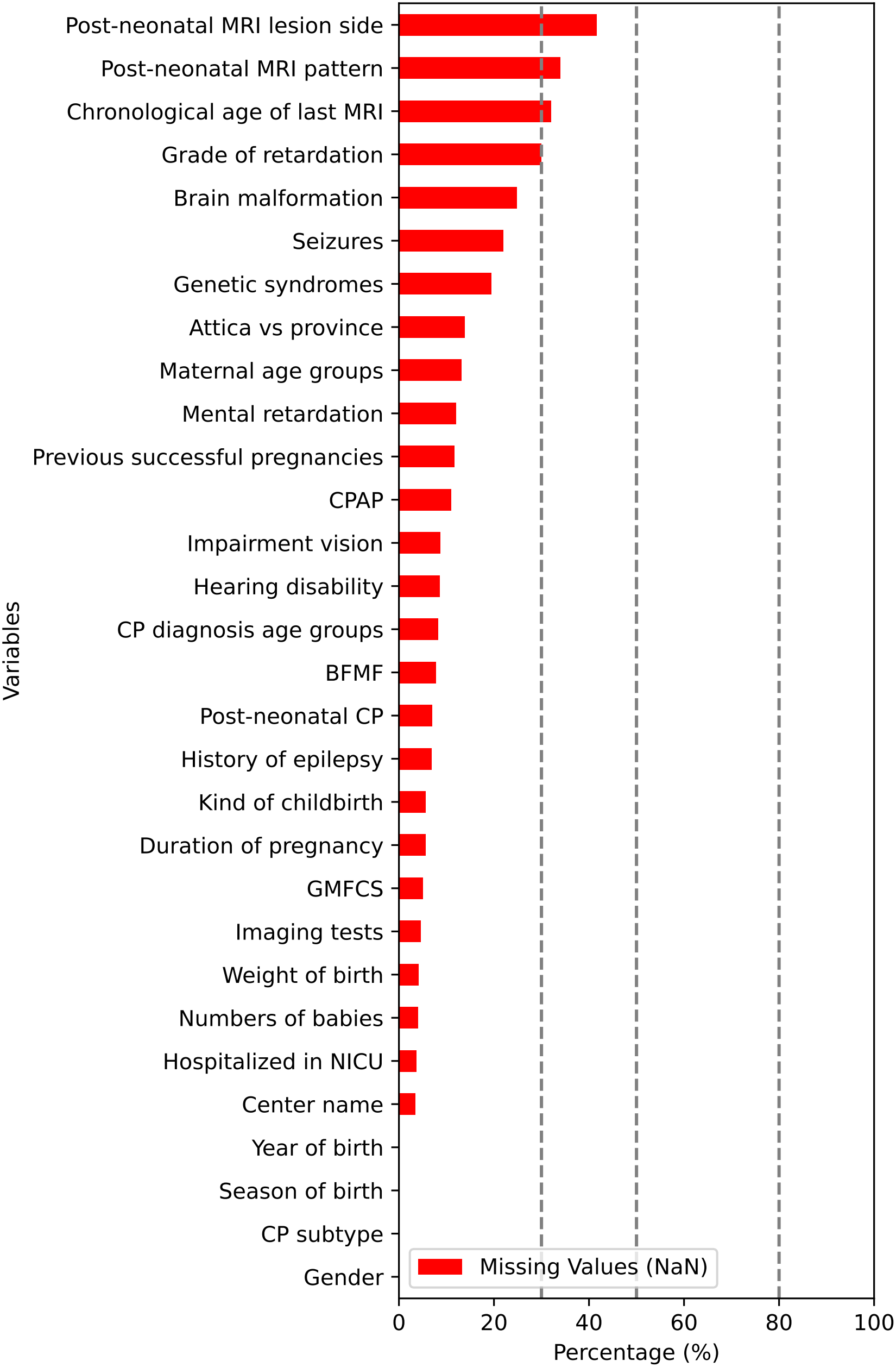
Percentage of missing values per variable in the 1,093 analyzed children. Mental retardation (intellectual disability) was removed before modeling (Section 5.3).

**Figure S2:**
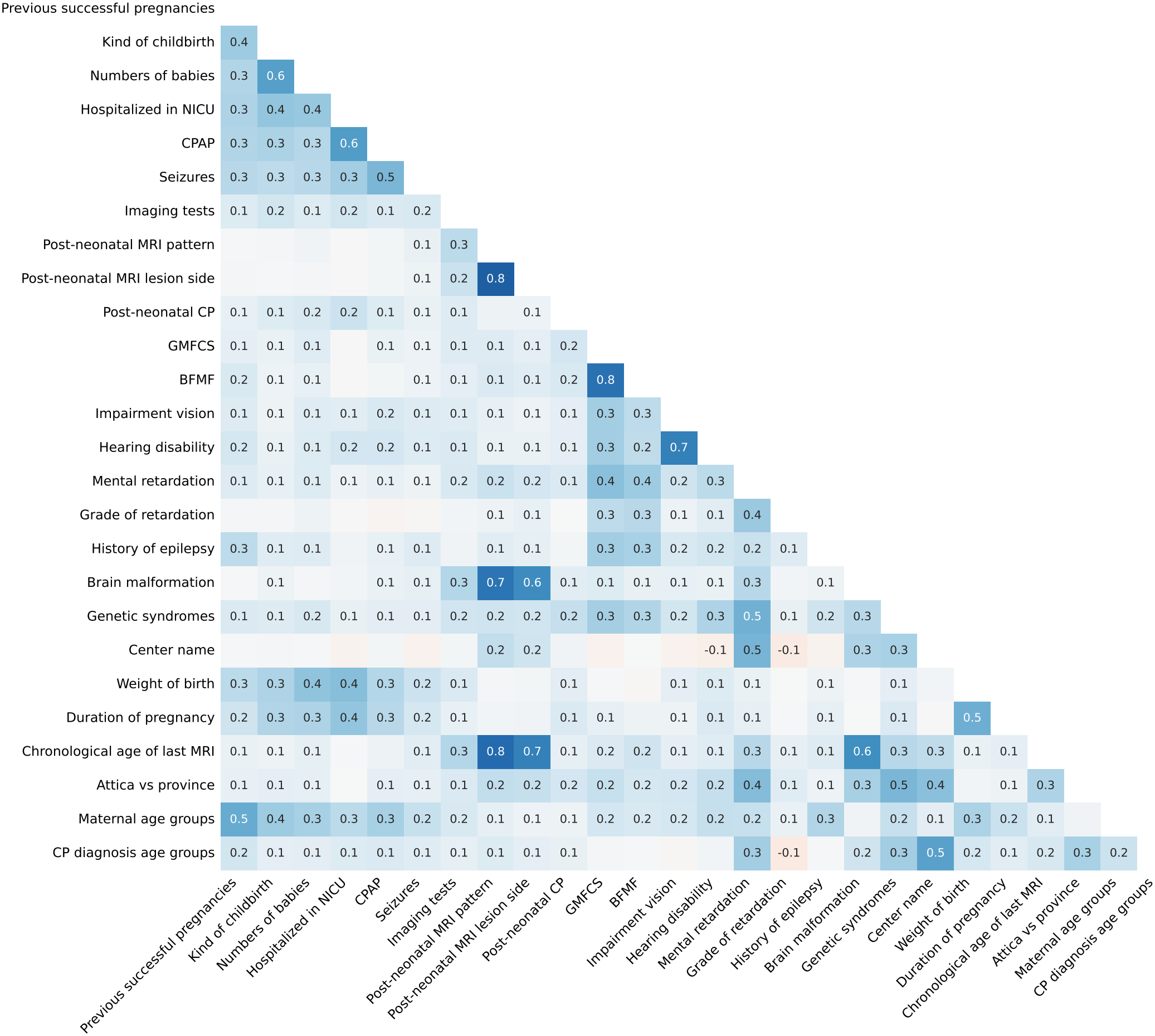
Correlation of missingness between variables in the 1,093 analyzed children. Values near 1 indicate variables that are usually missing together. Variables without missing values are not shown, and blank cells indicate correlations near 0. **Zoom for clarity**.

**Figure S3:**
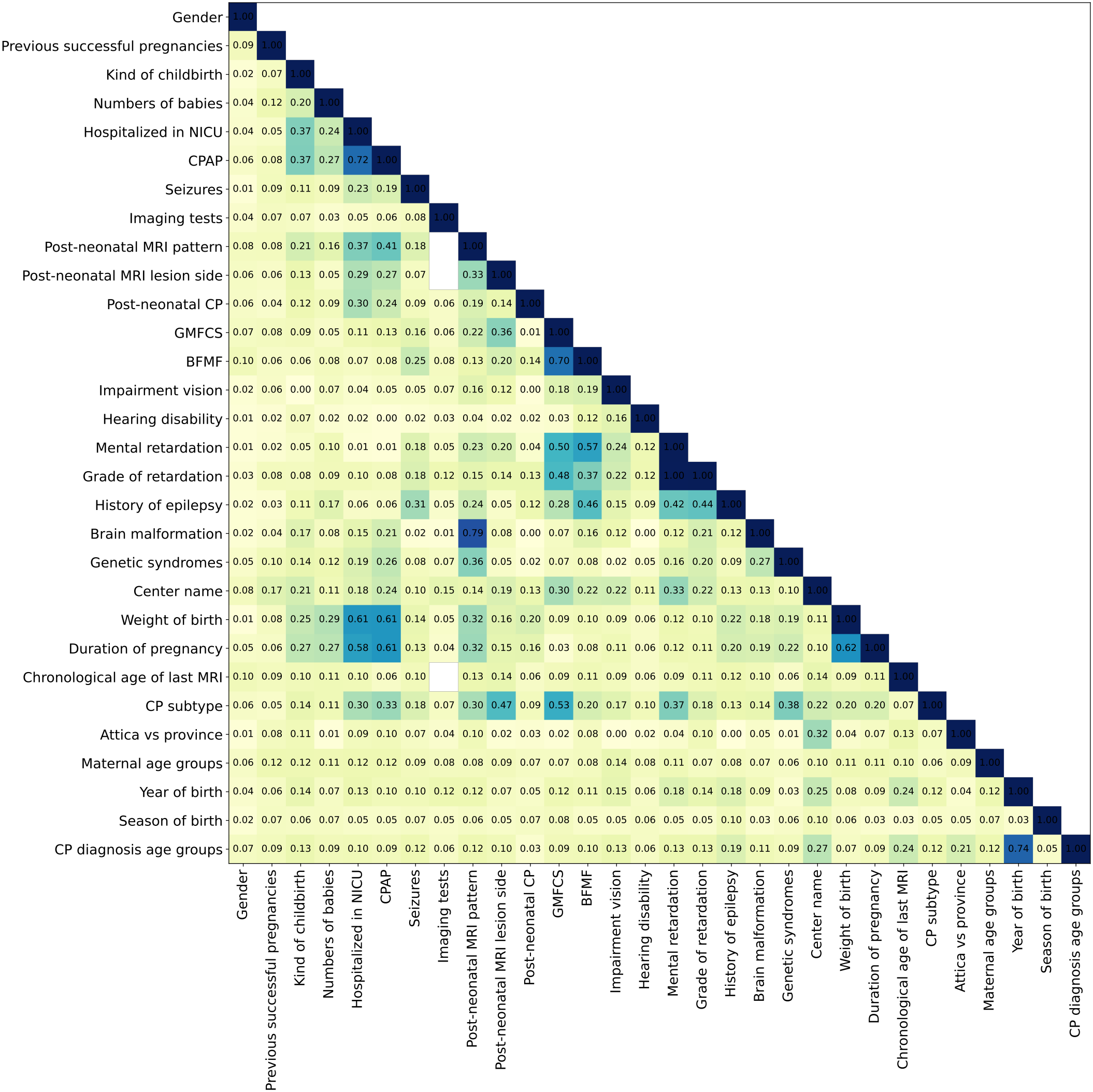
Cramér’s V between variable pairs in the 1,093 analyzed children before imputation, with BFMF and intellectual disability grade at their original levels. Blank cells could not be computed because all children with recorded MRI findings had one imaging test. **Zoom for clarity**.

